# A healthy food prescription incentive program did not improve glycemia in adults with diabetes and food insecurity: A pragmatic randomized controlled trial

**DOI:** 10.64898/2026.12.16.26370574

**Authors:** Dana Lee Olstad, Reed F Beall, Eldon Spackman, Sharlette Dunn, Richard T Oster, Kienan Williams, Lorraine L Lipscombe, Terry Saunders-Smith, Sara Scott, Teagan Mauthe, Tyler Williamson, Gabrielle L Zimmermann, Brendan Cord Lethebe, Carolyn Dunbar, Seth A. Berkowitz, Saania Tariq, Kieran JD Steer, Alun L. Edwards, Laura White, Patrick Lightning, Jackie Bromely, Karin Meneen, Britt Voaklander, Richard Lewanczuk, David JT Campbell

## Abstract

**Objectives:** To examine the effects of a healthy food prescription incentive program on the glycosylated hemoglobin levels (A1C) of adults with diabetes experiencing food insecurity, including among Indigenous adults.

**Design:** Single-blind, two-arm, parallel group pragmatic randomized controlled trial with blinded endpoint evaluation.

**Setting:** The trial was conducted from May 2021 to March 2025 in Alberta, Canada.

**Participants:** 596 adults with type 2 diabetes who were experiencing food insecurity, including 73 Indigenous adults.

**Intervention:** Participants were randomized 1:1 to a healthy food prescription comparison (n=297) or a healthy food prescription incentive group (n=299) for 12 months. Both groups received a healthy food prescription. The incentive group also received a weekly incentive of CDN $10.50/household member to purchase healthy foods in supermarkets for 12 months.

**Main outcome measures:** Data were collected at baseline, mid- (6 months), post- (12 months) and 6-months post-intervention (18 months). The primary outcome was A1C post-intervention. Secondary outcomes encompassed other clinical health markers (% with elevated A1C, fructosamine, blood pressure, blood lipids, BMI, waist circumference), need for anti-hyperglycemic medication/insulin, food insecurity, and dose-response analyses; with exploratory subgroup analyses among Indigenous adults and other subgroups.

**Results:** All 596 participants were included in the intention-to-treat analysis. At baseline, the mean age was 58.2 years (SD 12.1), 360 (60.4%) identified as women, 413 (69.3%) were White, 73 (12.2%) were Indigenous and mean A1C was 8.00% (SD 1.27). There were no between group differences in A1C (β −0.06, 95% CI: −0.29 to 0.16; p=0.59), other clinical health markers, need for anti-hyperglycemic medication/insulin or food insecurity at mid- or post-intervention. However, fructosamine (measure of blood glucose over past 2-3 weeks) was significantly lower in the incentive group relative to the comparison group at mid-intervention (β −8.71, 95% CI −16.83 to −0.59; p=0.04). At 6-months post-intervention, there was some evidence of between-group differences in A1C in our main pre-specified (β −0.25, 95% CI: −0.51 to 0.002; p=0.05) and exploratory sensitivity analyses (β −0.29, 95% CI: −0.53 to −0.04; p=0.02). There was no evidence of dose-response associations or differential program effects among Indigenous adults or other subgroups.

**Conclusions:** This study found no effect of a healthy food prescription incentive program on A1C post-intervention among adults with diabetes experiencing food insecurity.

**Trial Registration:** ClinicalTrials.gov Identifier: NCT04725630.

**What is already known on this topic:** Food is Medicine interventions are a form of social prescribing that integrates provision of nutritious food into healthcare settings; these programs are being implemented to improve blood glucose levels among adults with diabetes and food insecurity based largely on positive evidence from studies with weak designs.

Recently, two randomized controlled trials (RCTs) found no effects of produce prescriptions on glycemia in adults with diabetes and food insecurity; however, these trials left many unanswered questions as they did not consider the importance of the entire dietary pattern in optimizing blood glucose levels.

In addition, prior trials did not scale benefits by household size, conduct dose-response analyses, examine the sustainability of program effects post-intervention, or explore effects among Indigenous adults.

**What this study adds:** Despite unique design features intended to enhance intervention effectiveness, this RCT found no effects or dose-response effects of a healthy food prescription incentive program on the A1C, blood pressure, blood lipids, BMI, waist circumference, need for anti-hyperglycemic medication/insulin or food insecurity of adults with diabetes experiencing food insecurity at mid- or post-intervention, either overall or among pre-specified subgroups.

Fructosamine (measure of blood glucose over past 2-3 weeks) was significantly lower in the incentive group relative to the comparison group at mid-intervention, and there was evidence suggestive of a larger decline in A1C in the incentive group relative to the comparison group 6-months post-intervention. However, the effect sizes were small and not clinically meaningful.

While enhancing access to healthy food is essential to improve glycemia among adults with diabetes and food insecurity, healthy food prescription programs as currently offered may not be sufficient to do so.

## INTRODUCTION

A healthy dietary pattern is a mainstay of diabetes self-management that is essential to manage blood glucose levels and prevent diabetes-associated macrovascular and microvascular complications.^1^ However, the higher costs of some healthier foods^2^ can present a barrier to following a healthy dietary pattern, particularly for individuals who are experiencing food insecurity. Food insecurity is an indicator of material deprivation, reflecting circumstances in which resources are so constrained that food quality or quantity must be sacrificed.^3^ Individuals with diabetes who are food insecure tend to have poor diet quality,^4–6^ which can lead to elevated blood glucose levels and higher rates of diabetes complications and acute care usage.^7–12^ Indeed, food insecurity is among the strongest predictors of being in the top 5% of high-cost healthcare users in Canada,^13^ and therefore its co-occurrence with diabetes—itself a highly prevalent and costly condition—has major implications for the sustainability of healthcare systems. Indigenous adults (First Nations, Inuit, and Métis in Canada) have a particularly high risk of diabetes and food insecurity,^3^ ^14^ experience inequities in access to care and diabetes outcomes, and are underrepresented in research.^15–17^ These disparities are rooted in the ongoing impacts of colonization, forced assimilation through the residential school system, and resulting inequities in the social determinants of health (such as poverty, disrupted traditional food systems, and systemic racism).^18^

Food is Medicine interventions are a form of social prescribing that integrate provision of nutritious food into healthcare services with the dual aim of addressing social drivers of poor health (e.g., food insecurity) while preventing and treating diet-related chronic disease, including produce prescriptions and medically tailored groceries and meals.^19^ Such interventions recognize that nourishing food is an essential aspect of evidence-based clinical care that should be accorded as much importance as other therapies.^20^ Produce prescriptions are increasingly being implemented to both prevent and treat type 2 diabetes among food insecure populations^19^ ^21^ ^22^ based largely on positive evidence from studies with weak designs (e.g., uncontrolled pre-post studies)^23–27^ and systematic reviews that included such studies.^28–30^ Recently, two large randomized controlled trials (RCTs) found no impact of produce prescriptions on the glycosylated hemoglobin (A1C) levels and other clinical health markers of adults with diabetes and food insecurity, although some self-reported outcomes—including self-rated health, fruit and vegetable intake and food insecurity—improved in one trial.^31^ ^32^ Although important, these two trials had limitations as they provided small financial subsidies to purchase produce alone, which discounts the importance of the entire dietary pattern in optimizing blood glucose levels. Subsidies in previous trials were also not scaled by household size, making it unclear if the focal participant received the full intended benefit. Scaled benefits are particularly essential in households with children, as parents tend to shield their children from household food insecurity.^33^ Both trials also provided direct food subsidies; however, from an implementation perspective, it may be more feasible to offer incentives to purchase healthy foods rather than to directly subsidize them to maximize program uptake by retailers. Neither trial conducted dose-response analyses to discern optimal benefit levels, nor did they assess the sustainability of any effects post-intervention. Finally, despite having some of the highest rates of diabetes and food insecurity,^34^ ^35^ neither trial included a large subsample of Indigenous adults.

Therefore, the purpose of this RCT was to examine the effects of a healthy food prescription incentive program on the A1C of adults with diabetes experiencing food insecurity, including among Indigenous adults.

## METHODS

### Study design

This was a single-blind, two-arm, parallel group pragmatic RCT with blinded endpoint evaluation conducted from May 2021 to March 2025 in the province of Alberta, Canada. A detailed study protocol has been published^36^ and protocol deviations are reported in the Supplementary Appendix (Table S1). Our methods are briefly described herein in accordance with CONSORT and TIDieR guidelines. Ethical approval was obtained from the University of Calgary Conjoint Health Research Ethics Board (REB20-0543) and the University of Alberta Health Research Ethics Board Biomedical Panel (Pro00107116). Participants provided written or oral informed consent to participate. The study was prospectively registered on clinicaltrials.gov (NCT04725630; January 19, 2021). As the intervention was low risk, a Data Safety Monitoring Committee was not required; adverse events were not recorded, and interim analyses were not conducted. However, given the inclusion of Indigenous participants, an Indigenous Advisory Board prospectively reviewed all study procedures to actively protect the safety of Indigenous participants while embedding the core principles of relevance, reciprocity, respect, and equity.^37^

### Participants and setting

A total of 596 adults (18-85 years) with type 2 diabetes (or diabetes of unknown etiology) who were experiencing food and/or financial insecurity were recruited, including 73 Indigenous adults. Participants were recruited via referrals from healthcare providers working in primary care clinics and community settings and via self-referral. To be eligible, individuals had to have experienced food insecurity in the past 6 months^38–40^ or indicate that it was difficult/very difficult to make ends meet,^41–43^ have an A1C of 6.5-12%, be willing to shop in study-affiliated supermarkets and be able to communicate in English or have someone to translate. Participants could not reside in a facility that provided meals (e.g., shelter, long term care), be pregnant/breastfeeding or trying to conceive, be participating in other clinical trials that might interfere, plan to leave Canada for more than 2 weeks during the study, or reside with a current or previous participant. We also excluded individuals with self-reported metabolic decompensation, eating disorders, diabetic ketoacidosis or hyperglycemic hyperosmolar emergencies in the past 12 months, or a severe hypoglycemic event in the past 3 months.

### Sample size calculation

A total of 594 adults were required to detect a clinically meaningful difference in A1C of 0.5%^44^ with 90% power, assuming a standard deviation of 1.4%,^45^ 5% type 1 error, 30% attrition and potential design effects based on sampling in different clinics/communities (25% inflation).

### Randomization

Participants were randomized to a healthy food prescription incentive group (n=299) or a healthy food prescription comparison group (n=297) in a 1:1 allocation ratio using a computer-generated, concealed, blocked randomization sequence created by an independent statistician. Randomization was stratified by gender (man, trans-man, non-binary; woman, trans-woman), recruitment location (urban setting; rural setting; Indigenous clinic) and baseline A1C (6.5-8.5%; 8.6-12%).

### Blinding

Participants could not be blinded to treatment allocation. However, participants were not made aware of our specific research objectives or hypotheses and we did not communicate the details of the intervention to individuals in the comparison group. Healthcare providers and researchers who collected and analyzed the data remained blinded. Unblinded research assistants who were not involved in collecting or analyzing the data communicated group assignments to participants, trained those in the incentive group to use the incentive and addressed any problems participants encountered on a study helpline.

### Intervention

At baseline, both groups received a standardized healthy food prescription pamphlet from their own or a study-associated healthcare provider that prescribed a healthy dietary pattern consistent with usual diabetes care, including sources of emergency food assistance.^36^ The incentive group also received a weekly offer to earn the equivalent of CDN $10.50/household member (i.e., CDN $1.50/day) in loyalty card points if they spent CDN $10.50/household member that week to purchase eligible whole, minimally processed healthy foods (Supplementary Appendix Table S2) in study-affiliated supermarkets. The incentive was delivered via participants’ loyalty card for the study-affiliated supermarket chain for 12 months. Participants were given a booklet and training regarding eligible healthy foods and processes for earning and redeeming the incentive. They could also contact a study helpline for assistance.

At baseline, each participants’ loyalty card was loaded with the equivalent of CDN $10.50/household member in loyalty card points. Loyalty points could be spent on anything in-store; however, participants who elected to use their points to purchase eligible healthy foods were rewarded with the equivalent of CDN $10.50/household member in loyalty card points that could be redeemed the following week. Participants could then continue this weekly earn-reward cycle for the full 12-month intervention period by using loyalty card points earned one week to purchase eligible healthy foods the following week without ever having to pay out-of-pocket for these foods. Alternatively, participants could also use their own funds to purchase eligible healthy foods and earn loyalty card points. Participants who did not shop weekly forfeited a portion of their incentives as offers to earn points expired after one week; this is distinct from the loyalty points themselves which never expired once they had been earned.

Each week, the study-affiliated supermarket chain loaded offers onto participants’ loyalty cards; points were automatically and instantly credited to their accounts once they spent the minimum amount on approved foods. Notably, 11 weeks into the trial we discovered that the intervention was not being delivered as intended, leading us to immediately terminate the trial. Once all problems had been rectified, we restarted the trial from baseline in January 2022. Previously recruited participants (n=15 incentive; n=16 comparison) remained in their original randomized groups and had their baseline data recollected. The intervention was restarted from baseline and delivery was closely monitored to ensure all participants in the incentive group received the full 12-month incentive. Our statistical models account for this protocol deviation.

### Data collection

The primary outcome was A1C post-intervention (12 months). Secondary outcomes assessed at 6, 12 and/or 18 months encompassed A1C, % of participants with elevated A1C (≥ 8.5%), fructosamine, blood lipids, blood pressure, BMI, waist circumference, need for anti-hyperglycemic medication/insulin, and food insecurity status and severity. Exploratory outcomes included perceived income adequacy and subjective social status. Participants received CDN $100 for completing data collection at baseline and post-intervention and CDN $50 at mid-intervention.

Other secondary and exploratory outcomes that will be described in forthcoming manuscripts include diet quality, intake of ultra-processed foods, skin carotenoid levels, patient-reported outcomes, work productivity and impairments, medication adherence and physical activity participation.

#### Questionnaire

Participants self-reported sociodemographic and health-related information via an electronic questionnaire using items from the Canadian Community Health Survey^46^ where available. Household food insecurity status and severity was assessed using Health Canada’s validated 18-item Household Food Security Survey Module modified to the past 6 months.^39^ ^40^ Responses were used to classify households as food secure (0 affirmative responses) or as marginally (≥ 1 affirmative responses), moderately (adult scale 2-5 affirmative responses; child scale 2-4 affirmative responses) or severely (adult scale ≥ 6 affirmative responses; child scale ≥ 5 affirmative responses) food insecure. Missing responses were filled in using established procedures.^47^ Subjective social status was assessed using the validated MacArthur Scale of Subjective Social Status national and community ladders.^48^ ^49^ Perceived income adequacy was assessed using the following validated question: “Thinking about your total monthly income, how difficult or easy is it for you to make ends meet?” and was dichotomized as difficult/very difficult and neutral/easy/very easy.^41–43^

#### Clinical health markers

Participants had a non-fasted blood sample taken at a local laboratory to quantify A1C, fructosamine (measure of blood glucose over the past 2-3 weeks) and blood lipids (total-, HDL- and LDL-cholesterol, triglycerides, apolipoprotein B). Blood samples were analyzed by Alberta Precision Laboratories and DynaLIFE Medical Labs.

Trained and blinded clinicians and researchers performed all physical measurements twice on each participant according to standardized protocols. Height was measured with a stadiometer and body weight was measured with a digital scale with no shoes and light clothing and used to calculate BMI. Waist circumference was measured at the mid-point between the lowest border of the rib cage and the iliac crest using a non-elastic measuring tape.^50^ Blood pressure was measured three times using oscillometric devices approved by Hypertension Canada. The first measurement was discarded and the last two were averaged.

#### Administrative health data

A1C results collected from routine clinical care were obtained from Alberta Health Services’ Analytics, Data Integration, Measurement and Reporting laboratory database for participants with missing values at any time point, provided that the administrative value was within 3 months of the relevant data collection point. Need for anti-hyperglycemic medication/insulin was quantified using the medication effect score^51^ based on information recorded in the Pharmaceutical Information Network Database.^52^ A higher value indicates a more intensive diabetes regimen.

### Data analysis

A pre-specified statistical analysis plan is provided in the Supplementary Appendix. Mixed effects linear regression models assessed between-group differences in A1C from baseline to post-intervention. The primary fixed effects of interest were the intervention group, a binary time indicator, and their interaction (intervention group × time). To address variations in data collection, models were adjusted for data source (study measured, administrative health data) and a restart cohort indicator variable (to identify the 31 participants who restarted the trial). To improve the precision of effect estimates, models were additionally adjusted for randomization stratification variables, age, ethnicity and Indigenous status, educational attainment, number of children living in the home, and self-reported diabetes duration. Repeated measures within participants and clustering by study site were accounted for using random intercepts.

Secondary and exploratory outcomes were modelled using mixed effects linear, logistic, or proportional odds (ordinal logistic) regression, with random intercepts for participants and study site. Models included intervention group, time, and an intervention group-by-time interaction as fixed effects. Models were additionally adjusted for the restart cohort indicator variable, randomization stratification variables and outcome-specific covariates. However, due to non-convergence, logistic models for household food insecurity status, perceived income adequacy, and % with elevated A1C required some or all covariates to be removed. The proportional odds assumption was evaluated using a Brant test.

Dose-response analyses examined whether A1C and food insecurity severity depended on the total value of incentives earned and redeemed. These analyses were conducted within the incentive group by including the incentive amount (per $100) earned or redeemed as an interaction term with the time variable. Pre-specified exploratory subgroup analyses for A1C and/or severity of household food insecurity were conducted by gender, recruitment location, Indigenous identity, food insecurity severity at baseline, baseline A1C (<8.5%, ≥8.5%) and baseline insulin use.

Data were analyzed March-September 2026 in R (4.6.0) by a blinded and independent analyst. Analyses were intention-to-treat using all available data from all 596 participants. Missing A1C data was low at 6 (n=52, 8.7%) and 12 months (n=53, 8.9%) but was higher at 18 months (n=158, 26.5%). All missing data were handled using full information maximum likelihood under a missing at random assumption. p<0.05 indicated statistically significant differences.

### Sensitivity analyses

Sensitivity analyses were conducted for all outcomes, including unadjusted models, per-protocol analyses, as-treated analyses, and models excluding participants who restarted the trial. Fourteen other sensitivity analyses were conducted to examine the impact of a variety of analytical decisions, as reported in the Supplementary Appendix.

### Patient and public involvement

This research was informed by substantial prior^53–57^ and ongoing engagement with patients experiencing financial barriers to chronic disease care. Patient partners living with diabetes and food insecurity helped to pilot test infrastructural supports, care pathways and implementation processes. Study participants provided ongoing feedback on the intervention and study procedures via a dedicated study helpline which helped to maintain intervention fidelity. Participants were also invited to describe their program experiences via a post-intervention questionnaire and during in-depth, semi-structured interviews (described in forthcoming manuscripts).

Importantly, an Indigenous Advisory Board helped to cultivate a culturally safe study environment that respected Indigenous worldviews, particularly those regarding food procurement and consumption, and participation in research.^37^ Involved Elders chose an appropriate name for the Board: Niiksokowaaks (Blackfoot), Wahkohmakanahk (Cree), and All My Relations (English). Members included a Treaty 6 Cree Elder with lived experience of type 2 diabetes, a Treaty 7 Blackfoot Elder with lived experience of type 2 diabetes, an Anishnawbek scholar, a Cree/Métis/settler health care provider and scholar, a Cree health care provider, a Blackfoot scholar and health systems professional, a Métis scholar, and 5 non-Indigenous health care professionals or researchers. The Board was also consulted on key matters pertaining to Indigenous participants throughout the trial and helped to co-create research materials for them. Board members reviewed and interpreted study findings, helped to formulate conclusions and endorsed publication of this manuscript.

## RESULTS

### Descriptives

Of the 10,286 individuals who expressed interest in participating, 297 were randomized to the comparison group and 299 to the incentive group (Figure 1). Participants had a mean age of 58.2 years (standard deviation (SD) 12.1), 360 (60.4%) identified as women, 413 (69.3%) were White, 73 (12.2%) were Indigenous, and 54 (9.1%) were Southeast Asian (Table 1). Nearly one quarter of participants (n=146) were born outside of Canada. The average household size was 2.2 (SD 1.3) and the majority (n=490, 82.2%) had no children living in the home. Only 195 (32.7%) participants were currently employed, 348 (58.4%) earned ≤ CDN $40,000/year, 493 (83.6%) reported it was difficult or very difficult to make ends meet and 353 (59.3%) lived in severely food insecure households (Table 1 and 2). Most participants were taking oral diabetes medications (n=464, 77.9%) but were not taking insulin (n=438, 73.5%). Mean baseline A1C was 8.00% (SD 1.27) and mean BMI was 35.7 kg/m^2^ (SD 9.8). Compared to participants who did not have data for any outcomes at 12 months (n=42), study completers were more likely to own their home (Supplementary Appendix, Table S3). Study completion status did not differ between the control and intervention groups.

**Figure 1.**
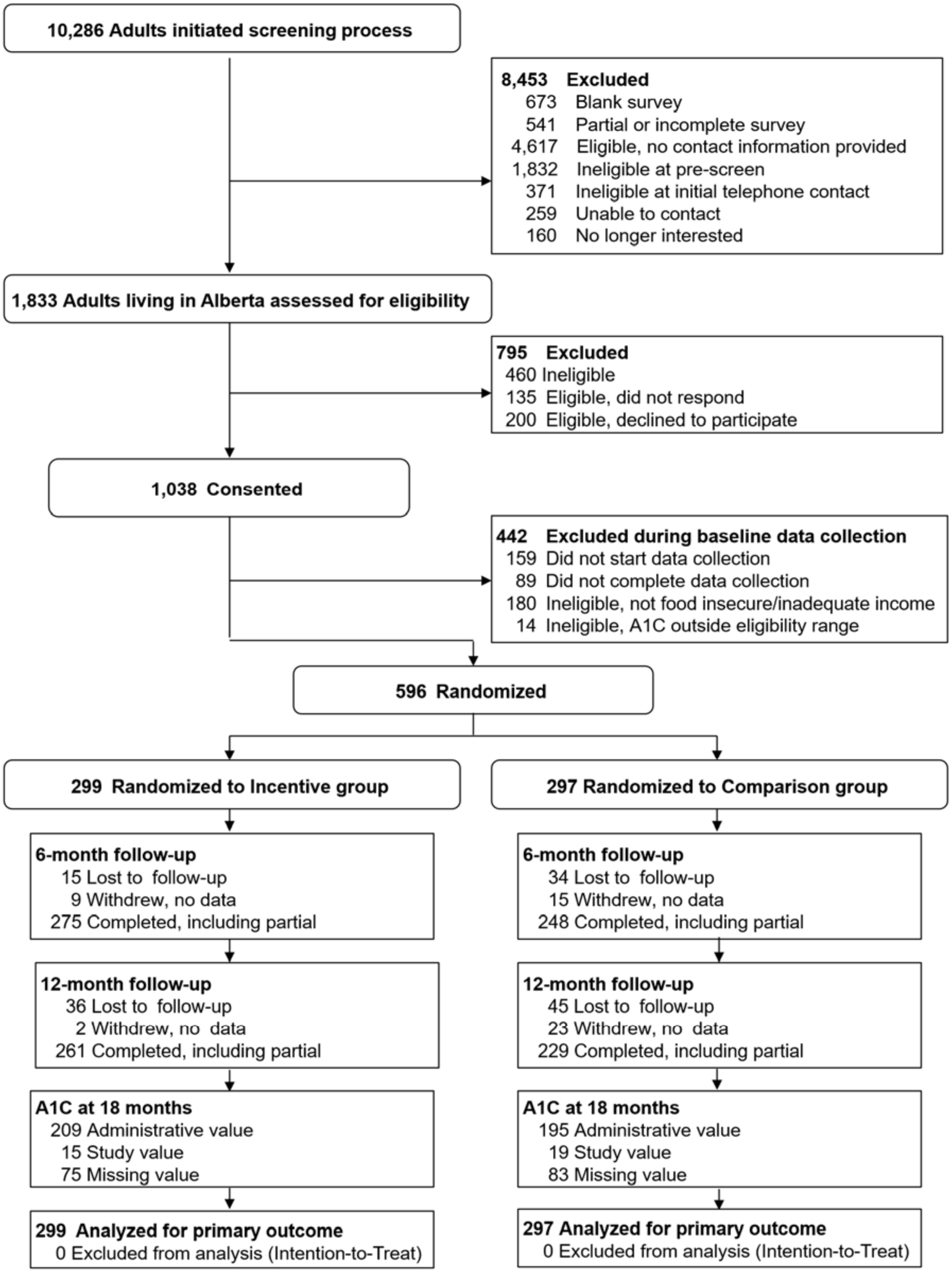
CONSORT diagram.

**Table 1.** Sociodemographic characteristics of participants at baseline.

|  | **No. (%)** |  |  |
| **Variable** | **Overall<br>(n=596)** | **Comparison group<br>(n=297)** | **Incentive group<br>(n=299)** |
|---|---|---|---|
| **Recruitment location** |  |  |  |
| **Urban setting** | 552 (92.6) | 275 (92.6) | 277 (92.6) |
| **Rural setting** | 36 (6.0) | 18 (6.1) | 18 (6.0) |
| **Indigenous clinic** | 8 (1.3) | 4 (1.3) | 4 (1.3) |
| **Gender identity** |  |  |  |
| **Man** | 233 (39.1) | 114 (38.4) | 119 (39.8) |
| **Woman** | 360 (60.4) | 181 (60.9) | 179 (59.9) |
| **Gender diverse** | 3 (0.5) | 2 (0.7) | 1 (0.3) |
| **Age (mean (SD))** | 58.2 (12.1) | 57.6 (12.7) | 58.8 (11.54) |
| **Participants who restarted the trial** | 31 (5.2) | 16 (5.4) | 15 (5.0) |
| **Number of children living in the home** |  |  |  |
| **0** | 490 (82.2) | 238 (80.1) | 252 (84.3) |
| **1** | 54 (9.1) | 31 (10.4) | 23 (7.7) |
| **2** | 34 (5.7) | 19 (6.4) | 15 (5.0) |
| **3** | 12 (2.0) | 6 (2.0) | 6 (2.0) |
| **4** | 6 (1.0) | 3 (1.0) | 3 (1.0) |
| **Household size** |  |  |  |
| **1** | 214 (35.9) | 105 (35.4) | 109 (36.5) |
| **2** | 203 (34.1) | 99 (33.3) | 104 (34.8) |
| **3** | 86 (14.4) | 42 (14.1) | 44 (14.7) |
| **4** | 56 (9.4) | 31 (10.4) | 25 (8.4) |
| **5** | 29 (4.9) | 15 (5.1) | 14 (4.7) |
| **6** | 5 (0.8) | 3 (1.0) | 2 (0.7) |
| **7** | 2 (0.3) | 2 (0.7) | 0 (0.0) |
| **8** | 0 (0) | 0 (0) | 0 (0) |
| **9** | 1 (0.2) | 0 (0.0) | 1 (0.3) |
| **Household size (mean (SD))** | 2.2 (1.3) | 2.2 (1.3) | 2.1 (1.2) |
| **Diabetes duration (mean (SD) years)** | 12.8 (9.8) | 12.5 (9.6) | 13.1 (9.9) |
| **Educational attainment** |  |  |  |
| **Less than high school** | 66 (11.1) | 29 (9.8) | 37 (12.4) |
| **High school diploma or certificate** | 128 (21.5) | 63 (21.2) | 65 (21.7) |
| **Trade certificate or diploma** | 86 (14.4) | 55 (18.5) | 31 (10.4) |
| **College, CEGEP, other non-university** | 150 (25.2) | 66 (22.2) | 84 (28.1) |
| **University certificate or diploma below bachelor level** | 49 (8.2) | 27 (9.1) | 22 (7.4) |
| **Bachelor’s degree** | 71 (11.9) | 34 (11.4) | 37 (12.4) |
| **University certificate or diploma above bachelor level** | 36 (6.0) | 19 (6.4) | 17 (5.7) |
| **Other** | 6 (1.0) | 2 (0.7) | 4 (1.3) |
| **Refuse to answer** | 4 (0.7) | 2 (0.7) | 2 (0.7) |
| **Ethnicity and Indigenous status<sup>a</sup>** |  |  |  |
| **White** | 413 (69.3) | 202 (68.0) | 211 (70.6) |
| **Indigenous** | 73 (12.2) | 38 (12.8) | 35 (11.7) |
| **Southeast Asian** | 54 (9.1) | 25 (8.4) | 29 (9.7) |
| **South Asian** | 23 (3.9) | 15 (5.1) | 8 (2.7) |
| **Black** | 23 (3.9) | 10 (3.4) | 13 (4.3) |
| **Middle Eastern** | 11 (1.8) | 3 (1.0) | 8 (2.7) |
| **Latin American** | 9 (1.5) | 7 (2.4) | 2 (0.7) |
| **Currently employed** | 195 (32.7) | 102 (34.3) | 93 (31.1) |
| **Income source** |  |  |  |
| **Wages/salaries** | 168 (28.2) | 82 (27.6) | 86 (28.8) |
| **Retirement benefits/savings** | 211 (35.3) | 103 (34.8) | 108 (36.1) |
| **Assured Income for the Severely Handicapped** | 75 (12.6) | 39 (13.1) | 36 (12.0) |
| **Provincial social assistance** | 44 (7.4) | 19 (6.4) | 25 (8.4) |
| **Employment insurance/workers compensation** | 26 (4.3) | 12 (4.1) | 14 (4.7) |
| **Income from self-employment** | 18 (3.0) | 11 (3.7) | 7 (2.3) |
| **Child tax benefit/family allowances** | 11 (1.8) | 5 (1.7) | 6 (2.0) |
| **Other (e.g., rental income, scholarships, child support, interest)** | 20 (3.4) | 14 (4.7) | 6 (2.0) |
| **None** | 12 (2.0) | 9 (3.0) | 3 (1.0) |
| **Don't know/refuse to answer** | 11 (1.8) | 3 (1.0) | 8 (2.7) |
| **Annual household income** |  |  |  |
| **<\$20,000** | 123 (20.6) | 65 (21.9) | 58 (19.4) |
| **\$20,000-\$39,999** | 225 (37.8) | 110 (37.0) | 115 (38.5) |
| **\$40,000-\$59,999** | 94 (15.8) | 47 (15.8) | 47 (15.7) |
| **\$60,000-\$79,999** | 52 (8.7) | 25 (8.4) | 27 (9.0) |
| **\$80,000-\$99,999** | 28 (4.7) | 13 (4.4) | 15 (5.0) |
| **≥\$100,000** | 29 (4.9) | 15 (5.1) | 14 (4.7) |
| **Don't know/refuse to answer** | 45 (7.6) | 22 (7.4) | 23 (7.7) |
| **Home ownership** |  |  |  |
| **Own** | 243 (40.8) | 117 (39.4) | 126 (42.1) |
| **Rent** | 339 (56.9) | 173 (58.2) | 166 (55.5) |
| **Don't know/refuse to answer** | 14 (2.3) | 7 (2.4) | 7 (2.3) |
| **Marital status** |  |  |  |
| **Married or common-law** | 210 (35.2) | 101 (34.0) | 109 (36.5) |
| **Single, never married** | 151 (25.3) | 83 (27.9) | 68 (22.7) |
| **Divorced or separated** | 178 (29.8) | 87 (29.3) | 91 (30.4) |
| **Widowed** | 54 (9.1) | 24 (8.1) | 30 (10.0) |
| **Refuse to answer** | 3 (0.5) | 2 (0.7) | 1 (0.3) |
| **Current smoking status** |  |  |  |
| **Not at all** | 499 (83.7) | 250 (84.2) | 249 (83.3) |
| **Occasionally** | 23 (3.9) | 13 (4.4) | 10 (3.3) |
| **Daily** | 73 (12.2) | 34 (11.4) | 39 (13.0) |
| **Refuse to answer** | 1 (0.2) | 0 (0.0) | 1 (0.3) |
| **Insulin use<sup>b</sup>** |  |  |  |
| **Yes** | 158 (26.5) | 79 (26.6) | 79 (26.4) |
| **No** | 438 (73.5) | 218 (73.4) | 220 (73.6) |
| **Oral anti-hyperglycemic medication use<sup>b</sup>** |  |  |  |
| **Yes** | 464 (77.9) | 227 (76.4) | 237 (79.3) |
| **No** | 132 (22.1) | 70 (23.6) | 62 (20.7) |

CEGEP, collège d'enseignement général et professionnel; SD, standard deviation.
Values may not add to 100 due to rounding.
<sup>a</sup>n=18 participants selected 2 ethnic identities and n=8 selected don’t know/refuse to answer.
<sup>b</sup>Values obtained from the Pharmaceutical Information Network Database.<sup>52</sup>

Over the 12-month intervention, participants earned 49.9% (SD 34.4) of the loyalty points they were eligible to receive. One-third (33.1%; n=99) earned ≥ 75% of their available incentives, whereas 8% (n=24) did not earn any incentives.

### Primary outcome

At 12 months, A1C declined by 0.17% (95% confidence interval (CI): −0.32 to −0.01; p=0.03) in the incentive group, with no change in the comparison group (Table 2; Figure 2). However, the between-group difference was not statistically significant (β −0.06, 95% CI: −0.29 to 0.16; p=0.59).

**Figure 2.**
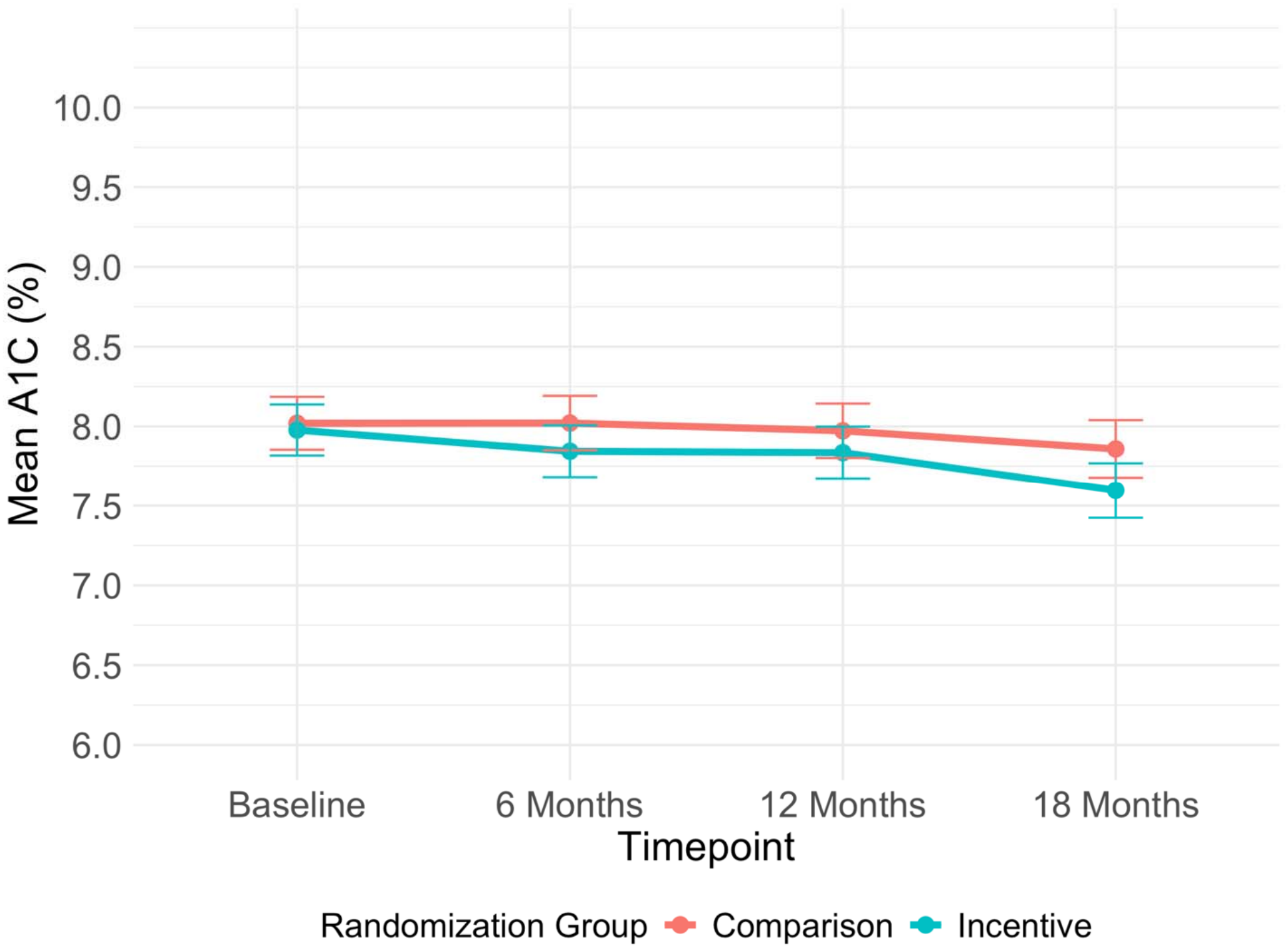
Mean hemoglobin A1C. Abbreviations: A1C, hemoglobin A_1C_

**Table 2.** Summary statistics and model fit estimates for primary and secondary outcomes.

|  |  |  | **Model fit estimates<sup>a,b,c</sup>** |  |  |  |  |  |
| **Outcomes<sup>d</sup>** | **Mean (SD) or n (%)** |  | **Comparison group change from baseline** |  | **Incentive group change from baseline** |  | **Between-group difference-in-difference** |  |
|  | **Comparison group (n=297)** | **Incentive group (n=299)** | **Estimate (95% CI)** | **p** | **Estimate (95% CI)** | **p** | **Estimate (95% CI)** | **p** |
|---|---|---|---|---|---|---|---|---|
| **Baseline** |  |  | NA |  | NA |  | NA |  |
| A1C (mean (SD) %) | 8.02 (1.30) [n = 297] | 7.98 (1.24) [n = 299] |  |  |  |  |  |  |
| Fructosamine (mean (SD) µmol/L) | 310.70 (54.26) [n = 293] | 313.83 (55.47) [n = 297] |  |  |  |  |  |  |
| Elevated A1C (n (%) ≥ 8.5%)) | 92 (31.0) [n = 297] | 84 (28.1) [n = 299] |  |  |  |  |  |  |
| Need for anti-hyperglycemic medication/insulin (mean (SD) medication effect score) | 2.11 (1.98) [n = 297] | 2.09 (2.00) [n = 299] |  |  |  |  |  |  |
| SBP (mean (SD) mmHg) | 133.25 (31.96) [n = 296] | 132.49 (17.85) [n = 299] |  |  |  |  |  |  |
| DBP (mean (SD) mmHg) | 79.88 (11.73) [n = 295] | 79.32 (11.51) [n = 299] |  |  |  |  |  |  |
| Apoliprotein B (mean (SD) mg/dL) | 0.87 (0.30) [n = 295] | 0.86 (0.29) [n = 299] |  |  |  |  |  |  |
| Triglycerides (mean (SD) mmol/L) | 2.33 (1.49) [n = 295] | 2.29 (1.58) [n = 292] |  |  |  |  |  |  |
| HDL (mean (SD) mmol/L) | 1.13 (0.30) [n = 294] | 1.15 (0.31) [n = 291] |  |  |  |  |  |  |
| LDL (mean (SD) mmol/L) | 2.05 (0.94) [n = 273] | 2.10 (1.00) [n = 277] |  |  |  |  |  |  |
| Total cholesterol (mean (SD) mmol/L) | 4.10 (1.07) [n = 273] | 4.20 (1.13) [n = 277] |  |  |  |  |  |  |
| BMI (mean (SD) kg/m<sup>2</sup>) | 35.99 (11.00) [n = 292] | 35.44 (8.49) [n = 296] |  |  |  |  |  |  |
| Waist circumference (mean (SD) cm) | 116.79 (19.16) [n = 296] | 116.05 (17.76) [n = 298] |  |  |  |  |  |  |
| Household food insecurity severity (n (%)) | [n = 296] | [n = 299] |  |  |  |  |  |  |
| Food secure | 9 (3.0) | 8 (2.7) |  |  |  |  |  |  |
| Marginally food insecure | 18 (6.1) | 21 (7.0) |  |  |  |  |  |  |
| Moderately food insecure | 88 (29.7) | 98 (32.8) |  |  |  |  |  |  |
| Severely food insecure | 181 (61.1) | 172 (57.5) |  |  |  |  |  |  |
| Household food insecurity status (n (%) food insecure) | 287 (97.0) [n = 296] | 291 (97.3) [n = 299] |  |  |  |  |  |  |
| PIA (n (%) neutral/easy/very easy) | 52 (17.7) [n = 294] | 45 (15.2) [n = 296] |  |  |  |  |  |  |
| SSS community (mean (SD); 1-10) | 4.38 (2.00) [n = 264] | 4.60 (2.20) [n = 263] |  |  |  |  |  |  |
| SSS national (mean (SD); 1-10) | 3.84 (1.87) [n = 284] | 3.94 (1.79) [n = 279] |  |  |  |  |  |  |
| **6 months** |  |  |  |  |  |  |  |  |
| A1C (mean (SD) %)<sup>e</sup> | 7.99 (1.45) [n = 265] | 7.83 (1.45) [n = 279] | β -0.08 (-0.23, 0.07) | 0.32 | β -0.17 (-0.31, -0.03) | 0.02 | β -0.09 (-0.29, 0.11) | 0.39 |
| Fructosamine (mean (SD) µmol/L) | 306.93 (54.58) [n = 215] | 311.65 (56.36) [n = 251] | β 0.12 (-5.80, 6.04) | 0.97 | β -8.59 (-14.15, -3.03) | <0.01 | β -8.71 (-16.83, -0.59) | 0.04 |
| Elevated A1C (n (%) ≥ 8.5%))<sup>f</sup> | 71 (26.8) [n = 265] | 71 (25.4) [n = 279] | OR 0.50 (0.24, 1.05) | 0.07 | OR 0.55 (0.26, 1.15) | 0.11 | OR 1.10 (0.39, 3.13) | 0.85 |
| Need for anti-hyperglycemic medication/insulin (mean (SD) medication effect score) | 2.10 (1.90) [n = 297] | 2.21 (1.87) [n = 299] | β -0.003 (-0.18, 0.18) | 0.98 | β 0.16 (-0.01, 0.33) | 0.07 | β 0.18 (-0.07, 0.42) | 0.16 |
| Household food insecurity severity (n (%))<sup>g</sup> | [n = 245] | [n = 274] | OR 0.29 (0.19, 0.44) | <0.01 | OR 0.19 (0.12, 0.28) | <0.01 | OR 0.65 (0.38, 1.12) | 0.12 |
| Food secure | 21 (8.6) | 40 (14.6) |  |  |  |  |  |  |
| Marginally food insecure | 21 (8.6) | 34 (12.4) |  |  |  |  |  |  |
| Moderately food insecure | 101 (41.2) | 100 (36.5) |  |  |  |  |  |  |
| Severely food insecure | 102 (41.6) | 100 (36.5) |  |  |  |  |  |  |
| Household food insecurity status (n (%) food insecure)<sup>h</sup> | 224 (91.4) [n = 245] | 234 (85.4) [n = 274] | OR 0.34 (0.15, 0.75) | <0.01 | OR 0.13 (0.05, 0.31) | <0.01 | OR 0.38 (0.12, 1.25) | 0.11 |
| PIA (n (%) neutral/easy/very easy)<sup>i</sup> | 57 (25.9) [n = 220] | 69 (27.4) [n = 252] | OR 2.05 (1.34, 3.14) | <0.01 | OR 3.18 (2.08, 4.86) | <0.01 | OR 1.55 (0.85, 2.82) | 0.15 |
| **12 months** |  |  |  |  |  |  |  |  |
| A1C (mean (SD) %)<sup>e</sup> | 7.95 (1.47) [n = 265] | 7.82 (1.59) [n = 278] | β -0.11 (-0.28, 0.07) | 0.23 | β -0.17 (-0.32, -0.01) | 0.03 | β -0.06 (-0.29, 0.16) | 0.59 |
| Fructosamine (mean (SD) µmol/L) | 315.53 (60.16) [n = 197] | 314.34 (66.76) [n = 253] | β 3.26 (-3.98, 10.49) | 0.38 | β 3.30 (-3.37, 9.96) | 0.33 | β -0.68 (-10.45, 9.09) | 0.89 |
| Elevated A1C (n (%) ≥ 8.5%))<sup>f</sup> | 79 (29.8) [n = 265] | 74 (26.6) [n = 278] | OR 0.99 (0.59, 1.68) | 0.98 | OR 0.88 (0.52, 1.49) | 0.63 | OR 0.88 (0.42, 1.86) | 0.74 |
| Need for anti-hyperglycemic medication/insulin (mean (SD) medication effect score) | 2.21 (1.87) [n = 297] | 2.29 (1.94) [n = 299] | β 0.10 (-0.10, 0.31) | 0.31 | β, 0.23 (0.05, 0.41) | 0.01 | β, 0.13 (-0.14, 0.39) | 0.35 |
| SBP (mean (SD) mmHg) | 129.35 (16.94) [n = 201] | 130.41 (35.78) [n = 256] | β -3.67 (-7.79, 0.45) | 0.08 | β -2.03 (-5.80, 1.73) | 0.29 | β 1.64 (-3.95, 7.22) | 0.57 |
| DBP (mean (SD) mmHg) | 77.30 (10.12) [n = 201] | 75.75 (9.97) [n = 256] | β -2.22 (-3.68, -0.77) | <0.01 | β -3.40 (-4.72, -2.08) | <0.01 | β -1.18 (-3.14, 0.79) | 0.24 |
| Apolipoprotein B (mean (SD) mg/dL) | 0.88 (0.33) [n = 196] | 1.17 (5.12) [n = 252] | β 0.01 (-0.42, 0.45) | 0.95 | β 0.30 (-0.11, 0.70) | 0.15 | β 0.28 (-0.31, 0.88) | 0.35 |
| Triglycerides (mean (SD) mmol/L) | 2.27 (1.63) [n = 194] | 2.15 (1.73) [n = 248] | β -0.06 (-0.28, 0.17) | 0.62 | β -0.17 (-0.37, 0.04) | 0.11 | β -0.11 (-0.41, 0.20) | 0.49 |
| HDL (mean (SD) mmol/L) | 1.16 (0.30) [n = 193] | 1.19 (0.34) [n = 247] | β 0.03 (0.04, 0.06) | 0.03 | β 0.04 (0.02, 0.07) | <0.01 | β 0.01 (-0.03, 0.05) | 0.54 |
| LDL (mean (SD) mmol/L) | 2.09 (0.94) [n = 189] | 2.07 (0.98) [n = 244] | β -0.02 (-0.11, 0.08) | 0.76 | β 0.00 (-0.09, 0.08) | 0.93 | β 0.01 (-0.12, 0.14) | 0.87 |
| Total cholesterol (mean (SD) mmol/L) | 4.24 (1.17) [n = 189] | 4.18 (1.15) [n = 244] | β 0.02 (-0.10, 0.14) | 0.73 | β, -0.01 (-0.11, 0.10) | 0.91 | β, 0.01 (-0.03, 0.05) | 0.74 |
| BMI (mean (SD) kg/m<sup>2</sup>) | 34.79 (9.13) [n = 199] | 34.62 (8.87) [n = 251] | β -1.37 (-2.52, -0.22) | 0.02 | β -0.71 (-1.76, 0.34) | 0.19 | β 0.66 (-0.90, 2.22) | 0.40 |
| Waist circumference (mean (SD) cm) | 113.28 (18.49) [n = 201] | 111.50 (18.64) [n = 255] | β -4.10 (-5.71, -2.50) | <0.01 | β -4.51 (-5.95, -3.06) | <0.01 | β -0.41 (-2.56, 1.75) | 0.71 |
| Household food insecurity severity (n (%))<sup>g</sup> | [n = 225] | [n = 259] | OR<sub>p</sub> 0.24 (0.15, 0.37) | <0.01 | OR<sub>p</sub> 0.18 (0.12, 0.28) | <0.01 | OR<sub>p</sub> 0.76 (0.43, 1.34) | 0.35 |
| Food secure | 25 (11.1) | 36 (13.9) |  |  |  |  |  |  |
| Marginally food insecure | 22 (9.8) | 28 (10.8) |  |  |  |  |  |  |
| Moderately food insecure | 83 (36.9) | 104 (40.2) |  |  |  |  |  |  |
| Severely food insecure | 95 (42.2) | 91 (35.1) |  |  |  |  |  |  |
| Household food insecurity status (n (%) food insecure)<sup>h</sup> | 200 (88.9) [n = 225] | 223 (86.1) [n = 259] | OR 0.26 (0.12, 0.58) | <0.01 | OR 0.14 (0.06, 0.33) | <0.01 | OR 0.53 (0.16, 1.72) | 0.29 |
| PIA (n (%) neutral/easy/very easy)<sup>i</sup> | 69 (30.4) [n = 227] | 89 (34.5) [n = 258] | OR 3.33 (1.81, 6.11) | <0.01 | OR 6.03 (3.12, 11.65) | <0.01 | OR 1.81 (0.83, 3.94) | 0.13 |
| SSS community (mean (SD); 1-10)<sup>g</sup> | 4.89 (2.34) [n = 200] | 4.96 (2.18) [n = 232] | β 0.54 (0.25, 0.83) | <0.01 | β 0.35 (0.08, 0.62) | 0.01 | β -0.19 (-0.59, 0.21) | 0.35 |
| SSS national (mean (SD); 1-10)<sup>g</sup> | 4.24 (2.05) [n = 203] | 4.39 (2.02) [n = 235] | β 0.38 (0.12, 0.65) | <0.01 | β 0.41 (0.16, 0.66) | <0.01 | β 0.03 (-0.34, 0.39) | 0.89 |
| **18 months** |  |  |  |  |  |  |  |  |
| A1C (mean (SD) %)<sup>e</sup> | 7.81 (1.59) [n = 214] | 7.54 (1.29) [n = 224] | β -0.37 (-0.79, 0.05) | 0.09 | β -0.62 (-1.05, -0.19) | <0.01 | β -0.25 (-0.51, 0.002) | 0.05 |
| levated A1C (n (%) ≥ 8.5%))<sup>f</sup> | 54 (25.2) [n = 214] | 41 (18.3) [n = 224] | OR 0.72 (0.43, 1.19) | 0.20 | OR 0.46 (0.26, 0.78) | <0.01 | OR 0.63 (0.30, 1.33) | 0.23 |

Abbreviations: A1C, hemoglobin A<sub>1C</sub>; BMI, body mass index; CI, confidence interval; DBP, diastolic blood pressure; HDL, high-density lipoprotein; LDL, low-density lipoprotein; OR, odds ratio; PIA, perceived income adequacy; SBP, systolic blood pressure; SD, standard deviation; SSS, subjective social status.
<sup>a</sup>Estimates labelled with β indicate conditional mean estimates from linear mixed models reporting within- and between-group differences.
<sup>b</sup>Estimates labelled with OR indicate results from a logistic mixed model reporting within-group and between-group differences.
<sup>c</sup>Estimates labelled with OR<sub>p</sub> indicate results from a proportional odds mixed model reporting within-group and between-group differences.
<sup>d</sup>All models are adjusted for gender, recruitment location, age, ethnicity and Indigenous status, educational attainment, number of children living in the home, diabetes duration, and restart cohort indicator variable. Baseline A1C is also adjusted for implicitly in models for A1C outcomes, and explicitly in models for non-A1C outcomes.
<sup>e</sup>Mean AIC is additionally adjusted for a data source indicator variable.
<sup>f</sup>Elevated A1C is adjusted for gender, age, and restart status only due to model non-convergence.
<sup>g</sup>Severity of household food insecurity and SSS are additionally adjusted for immigrant status, annual household income, home ownership, and marital status.
<sup>h</sup>Household food insecurity status is unadjusted due to model non-convergence.
<sup>i</sup>PIA is adjusted for gender and age only due to model non-convergence.

### Secondary outcomes

#### 6 months

At 6 months, A1C declined by 0.17% (95% CI: −0.31 to −0.03; p=0.02) in the incentive group, with no change in the comparison group (Table 2; Figure 2). However, the between-group difference was not statistically significant (β −0.09, 95% CI: −0.29 to 0.11; p=0.39). Fructosamine declined by 8.59 µmol/L (95% CI: −14.15 to −3.03; p<0.01) in the incentive group with no change in the comparison group; yielding a significant between-group difference of −8.71 µmol/L (95% CI −16.83 to −0.59; p=0.04). Although food insecurity status and severity declined significantly within both groups; there were no between-group differences. There were no within- or between-group differences in % with elevated A1C or need for anti-hyperglycemic medication/insulin.

#### 12 months

At 12 months, diastolic blood pressure, waist circumference, and food insecurity status and severity declined significantly within both groups, BMI declined significantly within the comparison group, need for anti-hyperglycemic medication/insulin increased significantly within the incentive group, and HDL increased significantly within both groups (Table 2; Figure 3). However, there were no between-group differences for these outcomes. There were no within- or between-group differences in fructosamine, % with elevated A1C, systolic blood pressure, apolipoprotein B, triglycerides, LDL or total cholesterol.

**Figure 3.**
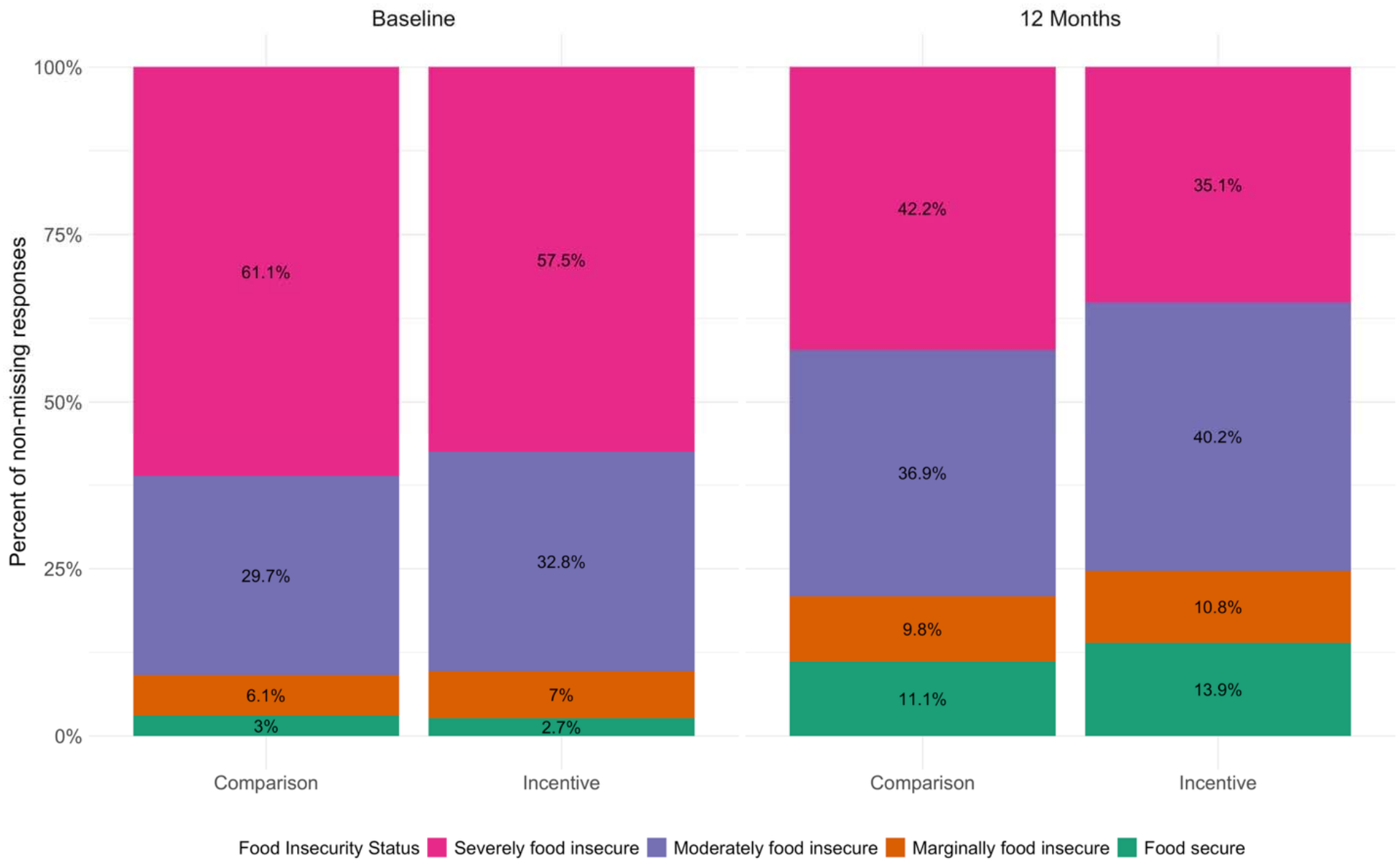
Severity of household food insecurity at baseline and 12 months.

#### 18 months

At 18 months, A1C declined by 0.62% (95% CI: −1.05 to −0.20; p<0.01) in the incentive group, with no change in the comparison group. The between-group difference was −0.25% (95% CI:-0.51 to 0.002; p=0.05). The % with elevated A1C declined significantly in the incentive group but did not change in the comparison group, with no between-group differences.

### Subgroup analyses

At 12 months, there were no between-group differences in A1C or the severity of household food insecurity in any subgroups (Table 3 and 4). The significant p values for the effects of the intervention on A1C among participants who were recruited from rural and Indigenous clinics were considered unreliable due to small cell sizes.

**Table 3.** Subgroup analysis of mean hemoglobin A1C at 12 months.

| **Subgroup** | **Difference-in-difference estimate (95% CI)<sup>a</sup>** | **P value** |
|---|---|---|
| **Overall** |  |  |
| **All participants** | -0.06 (-0.29, 0.16) | 0.59 |
| **Baseline household food insecurity severity** |  |  |
| **Food secure** | 0.87 (-0.10, 1.84) | 0.10 |
| **Marginally food insecure** | -0.09 (-0.84, 0.65) | 0.81 |
| **Moderately food insecure** | -0.27 (-0.67, 0.12) | 0.17 |
| **Severely food insecure** | 0.02 (-0.28, 0.32) | 0.88 |
| **Gender** |  |  |
| **Woman** | 0.04 (-0.26, 0.33) | 0.81 |
| **Man** | -0.21 (-0.56, 0.13) | 0.23 |
| **Gender diverse<sup>b</sup>** | -- | -- |
| **Recruitment location** |  |  |
| **Urban setting** | -0.05 (-0.29, 0.18) | 0.66 |
| **Rural setting<sup>c</sup>** | -1.10 (-1.83, -0.37) | 0.01 |
| **Indigenous clinic<sup>c</sup>** | 2.92 (0.80, 5.03) | 0.03 |
| **Indigenous identity** |  |  |
| **Indigenous** | -0.12 (-0.87, 0.64) | 0.76 |
| **Non-Indigenous** | -0.07 (-0.30, 0.17) | 0.59 |
| **Baseline A1C** |  |  |
| **Baseline A1C ≤ 8.5** | -0.15 (-0.35, 0.06) | 0.16 |
| **Baseline A1C > 8.5** | -0.02 (-0.57, 0.53) | 0.95 |
| **Baseline insulin use** |  |  |
| **Insulin** | 0.21 (-0.20, 0.63) | 0.31 |
| **No insulin** | -0.17 (-0.43, 0.10) | 0.22 |

Abbreviations: A1C, hemoglobin A<sub>1C</sub>; CI, confidence interval
<sup>a</sup>Reported values are the interaction term between treatment group and time using mixed effects linear regression, adjusted for gender, recruitment location, age, ethnicity and Indigenous status, educational attainment, number of children living in the home, diabetes duration, restart cohort indicator variable, and a data source indicator variable.
<sup>b</sup>Values could not be calculated due to small cell sizes.
<sup>c</sup>These estimates are unreliable due to small cell sizes.

**Table 4.** Subgroup analysis of severity of household food insecurity at 12 months.

| **Subgroup** | **Difference-in-difference OR<sub>p</sub> estimate (95% CI)<sup>a</sup>** | **P value** |
|---|---|---|
| **Overall** |  |  |
| All participants | 0.76 (0.43, 1.34) | 0.35 |
| **Gender** |  |  |
| Woman | 0.84 (0.40, 1.76) | 0.64 |
| Man | 0.63 (0.26, 1.51) | 0.30 |
| Gender diverse<sup>b</sup> | -- | -- |
| **Recruitment location** |  |  |
| Urban setting | 0.77 (0.43, 1.39) | 0.39 |
| Rural setting<sup>b</sup> | -- | -- |
| Indigenous clinic<sup>b</sup> | -- | -- |
| **Indigenous identity** |  |  |
| Indigenous<sup>c</sup> | 0.42 (0.09, 1.99) | 0.28 |
| Non-Indigenous | 0.86 (0.46, 1.58) | 0.62 |
| **Baseline A1C** |  |  |
| Baseline A1C ≤ 8.5 | 0.89 (0.46, 1.71) | 0.72 |
| Baseline A1C > 8.5 | 0.47 (0.15, 1.45) | 0.19 |
| **Baseline insulin use** |  |  |
| Insulin | 0.60 (0.19, 1.89) | 0.383 |
| No insulin | 0.85 (0.44, 1.65) | 0.64 |

Abbreviations: A1C, hemoglobin A<sub>1C</sub>; CI, confidence interval; OR, odds ratio
<sup>a</sup>Values are the interaction term between treatment group and time using mixed effects proportional odds logistic regression, adjusted for gender, recruitment location, age, ethnicity and Indigenous status, educational attainment, number of children living in the home, diabetes duration, baseline A1C, immigrant status, annual household income, home ownership, marital status, and restart cohort indicator variable.
<sup>b</sup>Values could not be calculated due to small cell sizes.
<sup>c</sup>Indigenous identity subgroup is unadjusted due to model non-convergence.

### Dose-response analyses

At 12 months, there was no evidence that program effects on A1C or the severity of household food insecurity differed by the value of incentives earned or redeemed (Table 5).

**Table 5.** Dose response analysis of mean hemoglobin A1C and severity of household food insecurity at 12 months.

| **Dose** | **Model estimate (β or OR<sub>p</sub>, 95% CI)** | **P value** |
|---|---|---|
| ***Change in A1C (%) from baseline to 12 months, per \$100 of incentive earned or redeemed*<sup>a</sup>** |  |  |
| Per \$100 incentive earned in first 6 months | -0.007 (-0.054, 0.039) | 0.76 |
| Per \$100 incentive earned in 12 months | -0.004 (-0.027, 0.020) | 0.75 |
| Per \$100 incentive redeemed in first 6 months | -0.009 (-0.048, 0.030) | 0.66 |
| Per \$100 incentive redeemed in 12 months | -0.002 (-0.019, 0.014) | 0.78 |
| ***Proportional OR of severity of household food insecurity between baseline and 12 months, per \$100 of incentive earned or redeemed*<sup>b</sup>** |  |  |
| Per \$100 incentive earned in first 6 months | 1.050 (0.938, 1.177) | 0.40 |
| Per \$100 incentive earned in 12 months | 1.017 (0.960, 1.077) | 0.57 |
| Per \$100 incentive redeemed in first 6 months | 1.041 (0.948, 1.144) | 0.40 |
| Per \$100 incentive redeemed in 12 months | 1.015 (0.976, 1.056) | 0.45 |

Abbreviations: A1C, hemoglobin A<sub>1C</sub>; CI, confidence interval; OR<sub>p</sub>, proportional odds ratio
Note: ‘Earned’ incentives are loyalty points awarded to the participant for purchasing eligible healthy foods. ‘Redeemed’ incentives are loyalty points spent by the participant on anything in-store. ‘Earned’ incentives could only originate from the study campaign; however, ‘redeemed’ points could originate from study or non-study campaigns.
<sup>a</sup>Values are the interaction term between time and the incentive value per \$100 from linear mixed effects models adjusted for gender, recruitment location, age, ethnicity and Indigenous status, educational attainment, number of children living in the home, diabetes duration, restart cohort indicator variable, and a data source indicator variable.
<sup>b</sup>Values are the interaction term between time and the incentive value per \$100 from proportional odds mixed effects models adjusted for gender, recruitment location, age, ethnicity and Indigenous status, educational attainment, number of children living in the home, diabetes duration, baseline A1C, immigrant status, annual household income, home ownership, marital status, and restart cohort indicator variable.

### Exploratory outcomes

At 6 months, perceived income adequacy increased significantly within both groups; however, there were no between-group differences (Table 2). At 12 months, perceived income adequacy and subjective social status increased significantly within both groups; however, there were no between-group differences.

### Sensitivity analyses

Sensitivity analyses, including per-protocol and as-treated analyses, did not change findings for our primary outcome (Supplementary Appendix, Tables S4-S14). For secondary outcomes, the near significant between-group difference in A1C at 18 months was maintained when multiple imputation was used to impute missing values (β −0.26; 95% CI: −0.51, 0.00; p=0.05) and when the first measure of A1C was used for participants who restarted the trial rather than the repeat measurement taken when the trial restarted (β −0.25; 95% CI: −0.51 to 0.00; p=0.05). In addition, the between-group difference in A1C at 18 months was statistically significant when the analysis was based on change in A1C from baseline to 18 months (β −0.29, 95% CI: −0.54 to −0.04; p=0.02) and when models were only adjusted for randomization stratification variables (β −0.25, 95% CI: −0.49 to −0.01; p=0.045). However, the latter two analyses were exploratory and not pre-specified. Finally, the between group difference in the proportion of patients with elevated A1C at 18 months was statistically significant among those who earned ≥75% of their incentives, favouring the incentive group (OR 0.32; 95% CI: 0.11, 0.91; p=0.03).

## DISCUSSION

### Principal findings

Many health problems ultimately stem from food insecurity and poor diet quality. It therefore stands to reason that healthcare systems may be able to improve patient health and reduce healthcare expenditures by directly addressing these factors within clinical care. However, we found no evidence that a 12-month healthy food prescription incentive program conferred statistically significant improvements in A1C or most secondary and exploratory outcomes among adults with diabetes and food insecurity mid- or post-intervention. Similarly, there was no evidence of dose-response associations or of effect heterogeneity among pre-specified subgroups defined by Indigenous identity, food insecurity severity, gender, recruitment location, A1C, or insulin use. Notably, fructosamine was significantly lower in the incentive group relative to the comparison group at mid-intervention, and there was suggestive evidence of a larger decline in A1C in the incentive group relative to the comparison group 6-months post-intervention. However, in both cases the effect sizes were small and not clinically meaningful.

### Comparison with previous studies and potential explanations

Our findings largely align with the two prior RCTs that tested the effects of produce prescriptions in similar populations. The first trial did not find any effects of a $65/month grocery voucher ($85/month for households with ≥ 6 people) on the A1C of 390 adults with diabetes and food insecurity over 6 months.^31^ Serum carotenoids, diet quality and financial insecurity were also unchanged, whereas self-reported general health and fruit and vegetable intake increased, and food insecurity declined marginally.^31^ ^58^ Another trial among 2155 adults with diabetes who were at risk of food insecurity found that an $80/month produce prescription led to small between-group differences in A1C of 0.2% at 12 months that favoured the control group, with no effects on blood pressure, BMI, emergency department or inpatient visits.^32^

Compared to prior trials that provided a fixed subsidy to purchase produce regardless of household size, our trial was unique in that it provided an incentive to purchase a variety of healthy foods with incentives scaled by household size. Despite these unique design features intended to enhance intervention effectiveness, we found no effects of the program on A1C post-intervention, similar to prior trials. There were small between-group differences in fructosamine mid-intervention which may suggest potential for short-term impacts; however, the between group differences were too small to be clinically meaningful. Taken together, findings to date highlight the difficulty of improving A1C and other clinical health markers among adults with diabetes and food insecurity via modest healthy food subsidies over 6-12 months, regardless of nuances in program design and population characteristics. Potential explanations for these collective findings may include insufficient impact on the key expected mediators of intervention impact—food insecurity and diet quality—the time limited and targeted nature of the interventions, and suboptimal intervention uptake.

First, our trial and others found limited evidence of effects on the key expected mediators of intervention effectiveness—food insecurity and diet quality (to be described in a forthcoming publication).^31^ ^58^ ^59^ This may indicate that the incentives were too small to meaningfully alter food insecurity and diet quality. Although our incentive was scaled by household size, because the mean household size was just 2.2 individuals, households were eligible to earn $92/month in incentives on average, which is not significantly higher than the benefit provided by prior RCTs.^31^ ^32^ However, in practice households received less than this amount—earning just half of their available incentives, which equates to $46/month on average. Our trial also began shortly before food inflation surged in Canada and many other nations, which eroded the real value of our incentive.^60^ At the mid-point of our trial in 2023, our incentive provided ∼15% of the annual cost to purchase a healthful diet in Canada.^61^ Although this amount is relatively substantial, the price of many other goods rose concurrently. As a result, infra-marginal households—those who were already spending at least as much on healthy foods as the value of our incentive—may have primarily used the incentive to purchase the healthy foods they would have bought regardless of the program, thereby freeing up their own funds to pay for other expenses that were now more costly.^62^ ^63^ This may explain why food insecurity declined in the incentive group, yet nearly 90% of households remained food insecure post-intervention, and why diet quality only improved marginally in the incentive group (forthcoming findings). Alternatively, participants may have simply added healthy foods to their existing unhealthy dietary patterns, which may not have been sufficient to yield appreciable biological benefits. Intra- or inter-household sharing of food may also be implicated, particularly in households with children, as parents may have spent most or all of the funds on their children.^33^ Higher incentives and/or complementary supports and interventions (e.g., transportation, childcare) may be needed to maximize the benefit of healthy food incentives in this population, particularly given that the majority of participants in our trial were severely food insecure.

On the other hand, the value of the incentive may not have been the problem. A growing body of evidence indicates that economic factors are not the primary determinants of diet quality or dietary inequities in Canada and other high-income nations.^64^ ^65^ Even in the US, large unrestricted cash transfers of up to $1,000/month have yielded limited and sometimes no improvements in dietary intake, food security and clinical health markers among adults with low incomes.^66–69^ Diet quality is universally poor, with food secure and/or higher income groups having only marginally better diet quality than those with lower incomes and/or food insecurity.^4^ ^70–72^ It may therefore be simplistic to assume that a healthy food incentive alone can improve the diet quality of adults with diabetes and food insecurity to the extent needed to improve A1C: additional resources are likely necessary but may not be sufficient to meaningfully improve diet quality in this population. We have previously made the case that educational attainment is a ‘super determinant’ of diet quality and dietary inequities, suggesting that alongside subsidies, complementary policies may be needed to simultaneously enhance educational attainment at a population level and thereby address the mechanisms through which it shapes diet quality, such as by enhancing cognitive skills, social networks, and employment conditions.^64^ ^65^

Our findings may also reflect the time limited and targeted nature of the incentive which temporarily addressed some economic challenges participants were experiencing but could not address the full scope of their health-related social and material needs, such as unstable housing, job insecurity and psychosocial stress. Indeed, our sample was highly disadvantaged, with nearly 60% experiencing severe food insecurity and having incomes <$40,000/year. Healthcare systems are not intended nor equipped to address patients’ social and material needs in a sustained manner, and they cannot address their root causes. More comprehensive, long-term, multicomponent interventions implemented in partnership with social service agencies may be needed to yield measurable health benefits in this population. Population-level policies that promote a more equitable distribution of education, income, power, wealth, and other social and material resources in society, alongside those that improve the quality of food environments, are also essential to address upstream root causes of diet-related chronic disease. Such a comprehensive policy package can offer synergistic dietary and health benefits that may support the effectiveness of Food is Medicine initiatives.

Finally, suboptimal uptake of the incentive may also partially account for our findings, as participants earned just half of their available incentives on average. Others have found subsidy redemption rates ranging from 18% to 100%,^29^ ^32^ ^73^ ^74^ indicating that incentive/subsidy usage is highly variable and program specific. Notably, our incentive could be used on a broad range of healthy foods, including all fruits, vegetables, and fresh meat, poultry and seafood, along with selected whole grains and dairy products. As such, all participants should have been able to find foods that matched their preferences, including culturally appropriate foods. Although all participants were trained to use the incentive, it may still have been overly complex for some. Our forthcoming qualitative analyses will provide additional dimensions for understanding reasons underlying the moderate uptake of our incentive. Nevertheless, as there was no evidence of dose-response associations in our trial or other trials in this population,^32^ suboptimal uptake is unlikely to fully explain our findings.

A novel aspect of our trial is that we assessed program effects 6-months post-intervention. Our primary analyses yielded suggestive evidence that A1C may have been lower in the incentive group relative to the comparison group 6-months post-intervention, and several exploratory sensitivity analyses found evidence of statistically significant between-group differences. However, the effect size was small and there was substantial missing data at this time point. Our forthcoming publications will show that diet quality was higher in the incentive group at 12 months and that participants reported that the list of incentivized foods served a critical educational function by directing them to diabetes-appropriate foods, consistent with prior studies.^62^ As such, it is possible that individuals in the incentive group learned to purchase and prefer some incentivized foods during the trial, and that they continued to do so following the trial, perhaps to an even greater extent. This should have been financially feasible as healthier diets are not substantially more costly than less healthy diets in Canada.^64^ ^75^ ^76^ The delayed impact on A1C may be due to dietary changes requiring time to alter mediating mechanisms (e.g., insulin sensitivity, gut microbial composition), which is consistent with the larger declines in A1C observed 6 months post-intervention than immediately post-intervention. Berkowitz et al^77^ similarly found that between-group differences in blood pressure were maintained 6-months post-intervention in their factorial trial of a healthy food subsidy compared to a healthy food box intervention among adults with hypertension and food insecurity. Our findings require further investigation in future longer-term RCTs.

An important strength of our trial was our close collaboration with the All My Relations Board to ensure study procedures were culturally appropriate for Indigenous participants.. Nevertheless, we did not find evidence that the intervention was effective among Indigenous adults, although caution is advised in interpreting these findings given that we were not powered for subgroup analyses. Moreover, our Indigenous participants lived in urban settings and thus excluded those living on reserves, in Métis settlements or in rural/remote areas; our findings should therefore not be extrapolated to all Indigenous adults.

### Strengths and limitations

This trial was unique as it examined the effects of a healthy food prescription program that incentivized the purchase of a variety of healthy foods (not just fruits and vegetables) among adults with diabetes and food insecurity, with benefits scaled by household size. We maximized external validity through a pragmatic design that leveraged an existing customer loyalty card system, by allowing clinicians to adjust the medical management of participants during the trial, and by conducting intention-to-treat analyses. Nevertheless, these factors may also have reduced the power of the trial to identify between-group differences, particularly given that adjusting medication and/or insulin dosage can more readily reduce A1C than dietary changes. However, medication adjustments should have been relatively balanced between randomized groups, and we controlled for these adjustments in sensitivity analyses. As uptake of the incentive was moderate, it is also important to position the trial as an *effectiveness* rather than an *efficacy* trial; findings may have differed if the incentive had been better utilized.

Our trial was conducted in one large Canadian province during an economically volatile period that encompassed the COVID-19 pandemic and a subsequent period of high inflation. Several key government policies were implemented during the study time frame to ease economic pressures on households (e.g., Canada Emergency Response Benefit, subsidized childcare), which may explain why food insecurity declined significantly in both groups and which may also limit generalizability of our findings to other jurisdictions and time periods. Moreover, our sample consisted primarily of middle-aged to older White adults who were highly disadvantaged and had class II obesity. Nevertheless, the RCT design, large sample size, objective primary outcome, blinded assessment, long duration of follow-up, use of administrative health data to fill in missing values, and extensive sensitivity analyses are important strengths that—together with the concordance of our findings with those from prior RCTs—suggest that healthy food prescription programs as currently offered do not improve glycemia among adults with diabetes and food insecurity.

### Clinical implications

Food is Medicine interventions align with principles of patient centred care by encouraging healthcare providers to consider the wholistic nutritional and social needs of their patients. However, while the nutritional health of patients is undoubtedly part of comprehensive clinical care, it is less clear whether healthcare systems are well-suited to address complex social determinants of health such as food insecurity. Access to food alone cannot address the complex causes of food insecurity, and therefore Food is Medicine interventions should be considered as complementary to upstream interventions that address its root causes. Further research is required to explore both the positive potential and the practical limits of Food is Medicine interventions given some positive findings in food insecure patients with other health conditions (e.g., hypertension)^77^ and for other types of Food is Medicine interventions (e.g., medically tailored groceries and meals).^59^ ^78^

## CONCLUSIONS

We found no evidence that a healthy food prescription incentive program improved A1C, other clinical health markers, need for anti-hyperglycemic medication/insulin or food insecurity over 12 months among adults with diabetes and food insecurity, nor was there evidence of dose-response associations. Our trial therefore sits alongside other RCTs finding that targeted, temporary interventions that subsidize the purchase of healthy foods have little to no effect on A1C and other clinical health markers among adults with diabetes and food insecurity. While enhancing access to healthy food is essential to improve glycemia among adults with diabetes and food insecurity, healthy food prescription programs as currently offered may not be sufficient to do so given the complex upstream causes of food insecurity—a conclusion with direct implications for how governments invest in Food is Medicine programs for this population.

## Data Availability

All data produced in the present study are available upon reasonable request to the authors

https://github.com/centre-for-health-informatics/foodrx-analysis

## Contributors

DLO, ES, RFB, SD, RTO, KW, LLL, TSS, SS, TW, GLZ, SAB, AE, LW, PL, JB, BV, RL, DJTC designed the study; ES, SD, RTO, KW, SS liaised with the Indigenous Advisory Board; PL, JB, KM, BV were members of the Indigenous Advisory Board; RFB, SD liaised with the study supermarket and Alberta Blue Cross; SD, TSS, TM managed the study; SD, TSS, TM, SS, CD, ST collected the data; BCL analyzed the data, DLO drafted the manuscript. All authors interpreted the data, critically edited and revised the manuscript and approved the final submission. DLO and DJTC are the guarantors. The corresponding author attests that all listed authors meet authorship criteria and that no others meeting the criteria have been omitted.

The authors acknowledge Loblaws for facilitating the provision and redemption of loyalty card points in their stores.

## Ethical approval

Ethical approval was obtained from the University of Calgary Conjoint Health Research Ethics Board (REB20-0543) and the University of Alberta Health Research Ethics Board Biomedical Panel (Pro00107116). Participants provided written or oral informed consent to participate.

## Data sharing

The code used to analyse the data in the paper can be found in Github: https://github.com/centre-for-health-informatics/foodrx-analysis. Due to concerns around historical misuse of research data provided by Indigenous participants, our Indigenous Advisory Board (All My Relations) requested that we not make our data publicly available, and we wish to respect their wishes. However, all data produced in the present study are available upon reasonable request to the authors.

## Transparency

The lead authors (DLO and DJTC) affirm that the manuscript is an honest, accurate, and transparent account of the study being reported; that no important aspects of the study have been omitted; and that any discrepancies from the study as planned and registered have been explained.

